# Scaling skill: comparing subjective versus objective assessments of simulated laparoscopic performance to differentiate laparoscopic experience

**DOI:** 10.64898/2026.12.22.26371281

**Authors:** Felix von Bechtolsheim, Karoline Tauscher, Jean-Paul Bereuter, Mark Enrik Geissler, Rona Berit Geissler, Lara Weber, Till Fischer, Sofia Schmidt, Nathalie Buck, Josephine Runge, Jasmin Hasanovic, Felicitas La Rosee, Grit Krause-Jüttler, Jürgen Weitz, Marius Distler, Florian Oehme

## Abstract

**Introduction:** Multiple approaches exist to assess laparoscopic performance. This trial compared the predictive value of objective metrics and subjective evaluations in distinguishing laparoscopic experience levels and identifying trained participants.

**Method:** Fifty-one participants across four different laparoscopic experience levels completed three laparoscopic tasks using a sensor-equipped box trainer. Laparoscopic performance was evaluated employing objective task time, force and motion metrics and subjective modified GOALS by experts, trained raters, and crowd workers.

**Results:** Objective metrics, specifically path length (ρ = - 0.41 to - 0.7; p < 0.003) and task time (ρ = - 0.44 to - 0.58; p < 0.001), correlated moderately with laparoscopic experience while force metrics demonstrated only weaker and selective correlation. Subjective GOALS assessments showed stronger correlations, with expert ratings correlating most (ρ = 0.65 to 0.73; p < 0.001), followed by trained raters (ρ = 0.6 to 0.69; p < 0.001), and crowd workers (ρ = 0.45 to 0.64; p < 0.001).

AUC analysis for detecting trained participants showed that task time, path length and GOALS provided the strongest discrimination (AUCs: 0.775 – 0.938). GOALS by experts and trained raters demonstrated the most consistent and highest diagnostic accuracy, achieving sensitivities > 81.6 % and specificities > 76.9 %.

**Conclusions:** Subjective assessment, especially by expert raters, remain the most reliable option for differentiating laparoscopic experience levels within a simulated, box-trainer setting. Trained raters in particular may offer a capable alternative to expert assessments, while objective metrics still require refinement for broader application.

## INTRODUCTION

In days gone by, Theodor Billroth and William Halstedt determined when the aspiring surgeons trained under them had reached a subjectively sufficient level of competence.(1,2) While modern training and surgical education demands more objective methods to distinguish between various levels of surgical expertise, this requirement has proven difficult to implement in practice, and there have been various attempts to measure the technical skills of surgeons.

In both research and clinical settings, various rating scales have been used to assess the surgeons technical skills with the most prominent examples being the Objective Structured Assessment of Technical Skills (OSATS), the Global Objective Assessment of Laparoscopic Skills (GOALS) and the Global Evaluative Assessment of Robotic Skills (GEARS).(3–6)

All of these rating tools usually rely on expert surgeons as raters, making them time-consuming, subjective, and limited by the availability of qualified surgeons.(6,7) Considering these limitations, some research explored outsourcing these evaluations to online crowd-workers, hypothesizing that aggregating a large number of independent ratings could approximate expert assessments. While this approach reduces processing time, it remains costly and lacks surgical expertise.(7–11) An additional, often overlooked option could be trained raters, who, based on very limited data, seem to be capable of providing reliable assessments of surgical skills.(12)

Finally, easily measurable, standardized and comparable objective parameters could offer an optimal solution for measuring and comparing the technical skills of surgeons. However, such measurements present technical challenges, requiring specialized sensors and equipment that may not be easily integrated into routine surgical practice.(7)

Given the increasing demand in surgical training, research and quality control for scalable, reliable, and efficient methods to assess surgical skill and competency, it is surprising how relatively rare and diverse the application of these methods is in practice. It is not helping that it remains unclear how these objective and subjective skill assessment approaches perform compared to each other.

Therefore, the primary aim of this study is to explore and compare subjective expert-, trained rater- and crowd-sourced skill assessment, as well as objective force and motion metrics, in their ability to differentiate between levels of laparoscopic experience and accurately identifying trained participants.

## MATERIAL AND METHODS

This trial was conducted as prospective, exploratory study (Supplementary Figure 1). The study design was approved by the local ethics committee of the TU Dresden (EK 285072016) and registered at the German Clinical Trials Register (DRKS00038183). This article was written in accordance with the STARD statement.(13)

**Figure 1:**
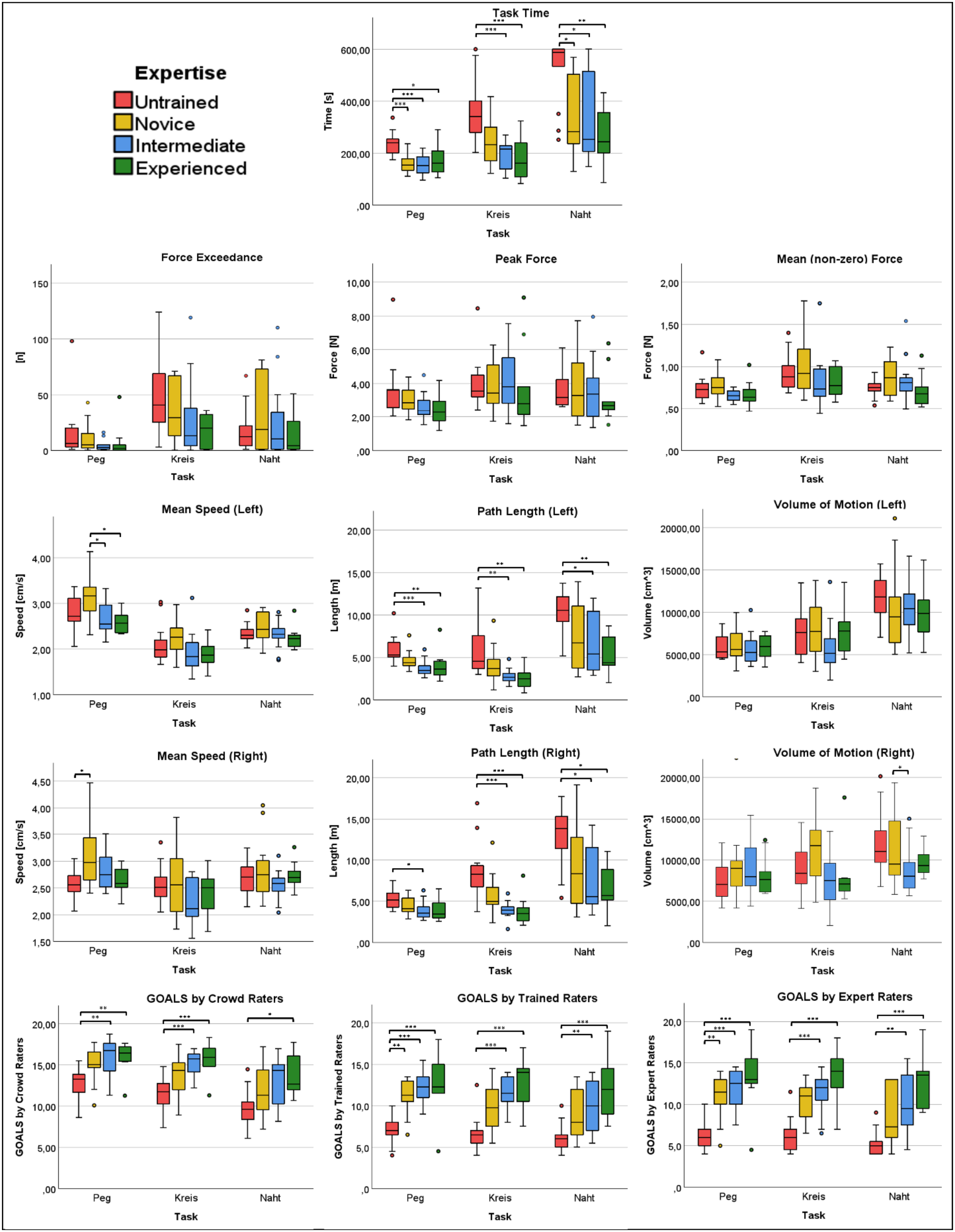
Box plots of differences between untrained, novice, intermediate and experienced participants. * p < 0.05; ** p < 0.01; *** p < 0.001.

### Participants

Fifty-one participants, consisting of medical students and surgeons were included. Laparoscopic experience was defined based on whether participants had received laparoscopic training previously or had operative experience in laparoscopic cases as primary surgeons. The participants were grouped into four experience groups:

1. **Untrained**: medical students and first year surgical residents with no prior training in laparoscopic surgery and no operative experience.
2. **Novices**: medical students and first year resident surgeons that received standardized training based on a Fundamentals of Laparoscopic Surgery (FLS) training curriculum until they reached a defined proficiency level.(14) Training and testing were separated and carried out on different days. Additionally, resident surgeons had a limit of a maximum of ten laparoscopic cases as primary surgeons.
3. **Intermediate**: trained surgical residents and surgeons with experience of more than 10 and up to a maximum of 100 laparoscopic cases as primary surgeons.
4. **Experienced**: trained surgeons with more than 100 laparoscopic cases as primary surgeons.

### Testing

All participants had to perform three tasks (Peg Transfer, Precise Cut, and Laparoscopic Suture and Knot) using a special box trainer (ForceSense® by MediShield, Delft, The Netherlands) equipped with sensors for measuring force interaction and motion parameters. Videos of all tasks were recorded and stored anonymously.

### Objective Measurements

The ForceSense® system enables the three-dimensional measurement of all force interactions and motions of laparoscopic instruments including following parameters: Task time, Peak Force, Mean non-zero force, Force exceedance, Instrument speed, Instrument path length and Volume of motion (Supplementary Material Table 1).

**Table 1:** Basic participant characteristics.

|  | **Untrained**<br>(n = 13) | **Novices**<br>(n = 14) | **Intermediates**<br>(n = 14) | **Experienced**<br>(n = 10) |
|---|---|---|---|---|
| **Gender [n (%)]** |  |  |  |  |
| Female | 8 (61.5) | 9 (64.3) | 4 (28.6) | 3 (30) |
| Male | 5 (38.5) | 5 (35.7) | 10 (71.4) | 7 (70) |
| **Age [years (IQR)]** | 24 (23-28.5) | 24 (22.7-28.7) | 34.5 (30.7-37) | 39 (36.5-44.2) |
| **Handedness [n (%)]** |  |  |  |  |
| Right | 11 (84.6) | 14 (100) | 12 (85.7) | 10 (100) |
| Left | 2 (15.4) | 0 (0) | 0 (0) | 0 (0) |
| Ambidextrous | 0 (0) | 0 (0) | 2 (14.3) | 0 (0) |
| **Occupation [n (%)]** |  |  |  |  |
| Student | 11 (84.6) | 10 (71.4) | 0 (0) | 0 (0) |
| Surgeon | 2 (15.4) | 4 (28.6) | 14 (100) | 10 (100) |
| **Semester** | 9 (9-9) | 9 (7-9) | n/a | n/a |
| **Years of professional experience [years]** | 0.85 (0.7-0.9) | 2.5 (2-3) | 6 (5-7.2) | 10.5 (8-18.2) |
| **Status [n (%)]** |  |  |  |  |
| Resident | 2 (15.4) | 4 (28.6) | 7 (50) | 0 (0) |
| Board certified | 0 (0) | 0 (0) | 6 (42.9) | 3 (30) |
| Consultant | 0 (0) | 0 (0) | 1 (7.1) | 4 (40) |
| Consultant in leading position | 0 (0) | 0 (0) | 0 (0) | 3 (30) |
| **Laparoscopic Training Course [n (%)]** | 0 (0) | 13 (92.9) | 12 (85.7) | 9 (90) |
| Dry-Lab | 0 (0) | 11 (78.6) | 6 (42.9) | 6 (60) |
| Virtual-Reality | 0 (0) | 1 (7.1) | 3 (21.4) | 3 (30) |
| Wet-Lab | 0 (0) | 1 (7.1) | 6 (42.9) | 8 (80) |
| Laparoscopic Assistance | 0 (0) | 2 (14.3) | 6 (42.9) | 6 (60) |
| Other | 0 (0) | 0 (0) | 0 (0) | 0 (0) |
| **Assistant in laparoscopic cases [n (%)]** |  |  |  |  |
| 0 | 12 (92.3) | 9 (64.3) | 1 (7.1) | 0 (0) |
| 1 to 10 | 1 (7.7) | 4 (28.6) | 0 (0) | 0 (0) |
| 11 to 50 | 0 (0) | 1 (7.1) | 6 (42.9) | 0 (0) |
| 51 to 100 | 0 (0) | 0 (0) | 4 (28.6) | 1 (10) |
| 101 to 200 | 0 (0) | 0 (0) | 2 (14.3) | 0 (0) |
| > 200 | 0 (0) | 0 (0) | 1 (7.1) | 9 (90) |
| **Primary surgeon in laparoscopic cases [n (%)]** |  |  |  |  |
| 0 | 13 (100) | 12 (85.7) | 0 (0) | 0 (0) |
| 1 to 10 | 0 (0) | 2 (14.3) | 0 (0) | 0 (0) |
| 11 to 50 | 0 (0) | 0 (0) | 9 (64.3) | 0 (0) |
| 51 to 100 | 0 (0) | 0 (0) | 5 (35.7) | 0 (0) |
| 101 to 200 | 0 (0) | 0 (0) | 0 (0) | 3 (30) |
| > 200 | 0 (0) | 0 (0) | 0 (0) | 7 (70) |
| **Laparoscopic cases per week [n (IQR)]** |  |  |  |  |
| as assistant | 0.5 (0-1) | 0 (0-0.7) | 1 (0.9-2) | 1.25 (1-2.1) |
| as primary surgeon | 0 (0-0) | 0 (0-0.4) | 1 (0.4-1.6) | 1.5 (0.9-3.5) |

### Subjective Measurements

A total of 153 videos (over 669 minutes) of all participants were recorded and rated by surgical experts, trained raters and crowd workers using a modified version of the Global Operative Assessment of Laparoscopic Skills (GOALS).(8) This modified GOALS relied on four items (Depth perception, Bimanual dexterity, Efficiency, Tissue handling) with a 5-point Likert scale each and thus a total of 4 to 20 points. All raters were blinded to the participants, and the videos were presented in random order.

The crowd assessment was conducted by 100 crowd workers per video using the commercial service of Clickworker GmbH (Essen, Germany). All crowd workers were naïve to the GOALS rating and did not receive any previous training. The trained raters consisted of two medical students with experience in laparoscopic training. The expert assessment was conducted by two board-certified surgeons with 6 years of experience in laparoscopic surgery and laparoscopic training. Each video was seen and rated by all trained and all expert raters. Both expert raters and trained raters were specifically trained to use GOALS to improve inter-rater reliability. The training included instruction based on sample videos, a defined annotation protocol, and finally the evaluation of a subset of videos until sufficiently good inter-rater reliability was achieved. Formal data collection began only once agreement among trained and expert raters on the calibration subset (20 videos) reached a pre-specified intraclass correlation coefficient threshold (ICC = 0.8). The two trained raters had prior exposure to laparoscopic simulation training but no independent operative experience.

### Statistical analysis

SPSS version 29 (IBM, Armonk NY, USA) was used for statistical analysis. The Kolmogorov-Smirnov test was applied to test continuous data for normality. Group differences were analyzed using ANOVA with Bonferroni correction. Association between assessments or metrics with laparoscopic experience were evaluated using Spearman’s Rho. An ordinal regression model was employed to analyze the predictive value of assessments or metrics on the surgical experience. Only significant variables in the univariate analysis were included in the multivariate analysis. Multicollinearity among the candidate predictors for the multivariate analysis was assessed using variance inflation factors (VIF) and tolerance, with VIF > 10 indicating multicollinearity. As several predictors substantially exceeded this threshold, the resulting multivariate models were not considered sufficiently stable for reliable interpretation and are therefore not reported as evidence in this manuscript.

Receiver operating characteristic (ROC) curves and area under the Curve (AUC) analysis were used to examine the discriminatory ability of variables between untrained and trained participants. Based on the best Youden’s index was used to determine cut-off values based on which the corresponding sensitivity, specificity and the predictive value were calculated. An intra-class correlation coefficient (ICC) was computed based on the rater group structure, either a two-way mixed-effects or a two-way random-effects model with absolute agreement was used to evaluate agreement within and between rater groups. A p-value < 0.05 was considered statistically significant.

## RESULTS

A total of 51 participants (47.1 % females; median age: 30 years) were included in this trial, of which 13 students or residents without previous laparoscopic training, 14 students and residents with basic laparoscopic training but without significant operative experience, 14 surgeons with intermediate laparoscopic experience and 10 surgeons with high experience in laparoscopic surgery (Table 1).

### Laparoscopic performance analysis

Across all tasks, task time decreased continuously with increasing experience, with a significant reduction between untrained participants and the other groups (p ≤ 0.004) (Figure 1, Supplementary Material Table 2). Force parameters on the other hand did not show systematic differences between groups, even though more experienced surgeons tended to use less force.

**Table 2:** Results of the AUC analysis for identifying trained participants. Cut-off thresholds were established using Youden’s index, with corresponding sensitivity, specificity, positive predictive value (PPV), and negative predictive value (NPV) reported. . Significant p-values are marked bold.

|  |  | **AUC** | **95 % CI** | **P-value** | **Cut-Off** | **Sensitivity (95 % CI)<br>[%]** | **Specificity (95 % CI)<br>[%]** | **PPV (95 % CI)<br>[%]** | **NPV (95 % CI)<br>[%]** |
|---|---|---|---|---|---|---|---|---|---|
| **Peg Transfer** | Task Time [s] | 0.903 | 0.781 – 0.960 | **< 0.001** | ≤ 193.83 | 81.6<br>(65.7–92.3) | 92.3<br>(64.0–99.8) | 96.9<br>(83.8–99.9) | 63.2<br>(38.4–83.7) |
|  | Force Exceedance [n] | 0.661 | 0.484 – 0.802 | 0.051 |  |  |  |  |  |
|  | Peak Force [N] | 0.705 | 0.520 – 0.841 | **0.013** | ≤ 3.56 | 84.2<br>(68.7–94.0) | 53.8<br>(25.1–80.8) | 84.2<br>(68.7–94.0) | 53.8<br>(25.1–80.8) |
|  | Mean (non-zero) Force [N] | 0.556 | 0.367 – 0.729 | 0.555 |  |  |  |  |  |
|  | Mean Speed (Left) [cm/s] | 0.513 | 0.321 – 0.656 | 0.88 |  |  |  |  |  |
|  | Mean Speed (Right) [cm/s] | 0.705 | 0.528 – 0.837 | **0.009** | ≥ 2.57 | 71.1<br>(54.1–84.6) | 61.5<br>(31.6–86.1) | 84.4<br>(67.2–94.7) | 42.1<br>(20.3–66.5) |
|  | Path Length (Left) [m] | 0.850 | 0.704 – 0.931 | **< 0.001** | ≤ 4.73 | 78.9<br>(62.7–90.4) | 84.6<br>(54.6–98.1) | 93.8<br>(79.2–99.2) | 57.9<br>(33.5–79.7) |
|  | Path Length (Right) [m] | 0.765 | 0.606 – 0.874 | **< 0.001** | ≤ 4.00 | 52.6<br>(35.8–69.0) | 92.3<br>(64.0–99.8) | 95.2<br>(76.2–99.9) | 40.0<br>(22.7–59.4) |
|  | Volume of Motion (Left) [cm<sup>3</sup>] | 0.545 | 0.291 – 0.631 | 0.615 |  |  |  |  |  |
|  | Volume of Motion (Right) [cm<sup>3</sup>] | 0.619 | 0.425 – 0.782 | 0.198 |  |  |  |  |  |
|  | GOALS by Crowd Raters | 0.866 | 0.733 – 0.939 | **< 0.001** | ≥ 14.64 | 78.9<br>(62.7–90.4) | 92.3<br>(64.0–99.8) | 96.8<br>(83.3–99.9) | 60.0<br>(36.1–80.9) |
|  | GOALS by Trained Raters | 0.938 | 0.831 – 0.979 | **< 0.001** | ≥ 10.25 | 81.6<br>(65.7–92.3) | 100.0<br>(75.3–100.0) | 100.0<br>(88.8–100.0) | 65.0<br>(40.8–84.6) |
|  | GOALS by Expert Rater | 0.936 | 0.835 – 0.977 | **< 0.001** | ≥ 8.5 | 89.5<br>(75.2–97.1) | 84.6<br>(54.6–98.1) | 94.4<br>(81.3–99.3) | 73.3<br>(44.9–92.2) |
|  |  | **AUC** | **95 % CI** | **P-value** | **Cut-Off** | **Sensitivity (95 % CI)<br>[%]** | **Specificity (95 % CI)<br>[%]** | **PPV (95 % CI)<br>[%]** | **NPV (95 % CI)<br>[%]** |
| **Precise Cut** | Task Time [s] | 0.883 | 0.741 – 0.952 | **< 0.001** | ≤ 271.48 | 81.6<br>(65.7–92.3) | 92.3<br>(64.0–99.8) | 96.9<br>(83.8–99.9) | 63.2<br>(38.4–83.7) |
|  | Force Exceedance [n] | 0.715 | 0.537 – 0.844 | **0.006** | ≤ 39 | 78.9<br>(62.7–90.4) | 61.5<br>(31.6–86.1) | 85.7<br>(69.7–95.2) | 50.0<br>(24.7–75.3) |
|  | Peak Force [N] | 0.522 | 0.360 – 0.680 | 0.789 |  |  |  |  |  |
|  | Mean (non-zero) Force [N] | 0.618 | 0.455 – 0.759 | 0.133 |  |  |  |  |  |
|  | Mean Speed (Left) [cm/s] | 0.536 | 0.297 – 0.638 | 0.682 |  |  |  |  |  |
|  | Mean Speed (Right) [cm/s] | 0.610 | 0.443 – 0.755 | 0.173 |  |  |  |  |  |
|  | Path Length (Left) [m] | 0.834 | 0.690 – 0.919 | **< 0.001** | ≤ 3.64 | 73.7<br>(56.9–86.6) | 84.6<br>(54.6–98.1) | 93.3<br>(77.9–99.2) | 52.4<br>(29.8–74.3) |
|  | Path Length (Right) [m] | 0.901 | 0.737 – 0.967 | **< 0.001** | ≤ 6.06 | 86.8<br>(71.9–95.6) | 92.3<br>(64.0–99.8) | 97.1<br>(84.7–99.9) | 70.6<br>(44.0–89.7) |
|  | Volume of Motion (Left) [cm<sup>3</sup>] | 0.553 | 0.380 – 0.713 | 0.543 |  |  |  |  |  |
|  | Volume of Motion (Right) [cm<sup>3</sup>] | 0.528 | 0.354 – 0.696 | 0.75 |  |  |  |  |  |
|  | GOALS by Crowd Raters | 0.884 | 0.748 – 0.951 | **< 0.001** | ≥ 13.56 | 81.6<br>(65.7–92.3) | 92.3<br>(64.0–99.8) | 96.9<br>(83.8–99.9) | 63.2<br>(38.4–83.7) |
|  | GOALS by Trained Raters | 0.905 | 0.752 – 0.967 | **< 0.001** | ≥ 8.5 | 81.6<br>(65.7–92.3) | 92.3<br>(64.0–99.8) | 96.9<br>(83.8–99.9) | 63.2<br>(38.4–83.7) |
|  | GOALS by Expert Rater | 0.919 | 0.803 – 0.969 | **< 0.001** | ≥ 8.75 | 81.6<br>(65.7–92.3) | 92.3<br>(64.0–99.8) | 96.9<br>(83.8–99.9) | 63.2<br>(38.4–83.7) |
|  |  | **AUC** | **95 % CI** | **P-value** | **Cut-Off** | **Sensitivity (95 % CI)<br>[%]** | **Specificity (95 % CI)<br>[%]** | **PPV (95 % CI)<br>[%]** | **NPV (95 % CI)<br>[%]** |
| **Laparoscopic Suture and Knot** | Task Time [s] | 0.848 | 0.693 – 0.933 | **< 0.001** | ≤ 524.51 | 84.2<br>(68.7–94.0) | 76.9<br>(46.2–95.0) | 91.4<br>(76.9–98.2) | 62.5<br>(35.4–84.8) |
|  | Force Exceedance [n] | 0.537 | 0.381 – 0.687 | 0.639 |  |  |  |  |  |
|  | Peak Force [N] | 0.590 | 0.428 – 0.734 | 0.257 |  |  |  |  |  |
|  | Mean (non-zero) Force [N] | 0.560 | 0.396 – 0.712 | 0.468 |  |  |  |  |  |
|  | Mean Speed (Left) [cm/s] | 0.488 | 0.324 – 0.654 | 0.888 |  |  |  |  |  |
|  | Mean Speed (Right) [cm/s] | 0.523 | 0.338 – 0.702 | 0.806 |  |  |  |  |  |
|  | Path Length (Left) [m] | 0.806 | 0.656 – 0.900 | **< 0.001** | ≤ 8.93 | 76.3<br>(59.8–88.6) | 84.6<br>(54.6–98.1) | 93.5<br>(78.6–99.2) | 55.0<br>(31.5–76.9) |
|  | Path Length (Right) [m] | 0.810 | 0.646 – 0.908 | **< 0.001** | ≤ 11.3 | 76.3<br>(59.8–88.6) | 76.9<br>(46.2–95.0) | 90.6<br>(75.0–98.0) | 52.6<br>(28.9–75.6) |
|  | Volume of Motion (Left) [cm<sup>3</sup>] | 0.656 | 0.487 – 0.793 | **0.049** | ≤ 9736.21 | 47.4<br>(31.0–64.2) | 92.3<br>(64.0–99.8) | 94.7<br>(74.0–99.9) | 37.5<br>(21.1–56.3) |
|  | Volume of Motion (Right) [cm<sup>3</sup>] | 0.715 | 0.536 – 0.845 | **0.007** | ≤ 10746.36 | 73.7<br>(56.9–86.6) | 69.2<br>(38.6–90.9) | 87.5<br>(71.0–96.5) | 47.4<br>(24.4–71.1) |
|  | GOALS by Crowd Raters | 0.775 | 0.602 – 0.887 | **< 0.001** | ≥ 10.58 | 73.7<br>(56.9–86.6) | 76.9<br>(46.2–95.0) | 90.3<br>(74.2–98.0) | 50.0<br>(27.2–72.8) |
|  | GOALS by Trained Raters | 0.867 | 0.727 – 0.942 | **< 0.001** | ≥ 6.75 | 84.2<br>(68.7–94.0) | 76.9<br>(46.2–95.0) | 91.4<br>(76.9–98.2) | 62.5<br>(35.4–84.8) |
|  | GOALS by Expert Rater | 0.903 | 0.777 – 0.961 | **< 0.001** | ≥ 5.75 | 89.5<br>(75.2–97.1) | 76.9<br>(46.2–95.0) | 91.9<br>(78.1–98.3) | 71.4<br>(41.9–91.6) |

Intermediate and experienced surgeons consistently had significantly shorter path lengths than untrained participants in all tasks (p ≤ 0.042) whereas other motion metrics (e.g. speed, volume of motion) showed only sporadic group differences and did not follow a consistent pattern.

In general, subjective GOALS assessments increased steadily with laparoscopic experience, but significant differences were seen between untrained participants and all other groups, respectively, with expert raters (p ≤ 0.027) showing the clearest separation between the laparoscopic experience levels, followed by trained raters (p ≤ 0.005) and crowd raters (p ≤ 0.042).

### Correlation of assessment methods with laparoscopic experience

Task time showed a moderate negative correlation with the expert levels consistently in all tasks (ρ = - 0.44 to -0.58; all p ≤ 0.001) (Figure 2). With force exceedance (ρ = -0.35 to -0.41; all p ≤ 0.013) and peak force (ρ = -0.42; p = 0.002), force parameters correlated only spot wise and at most moderately with laparoscopic experience.

**Figure 2:**
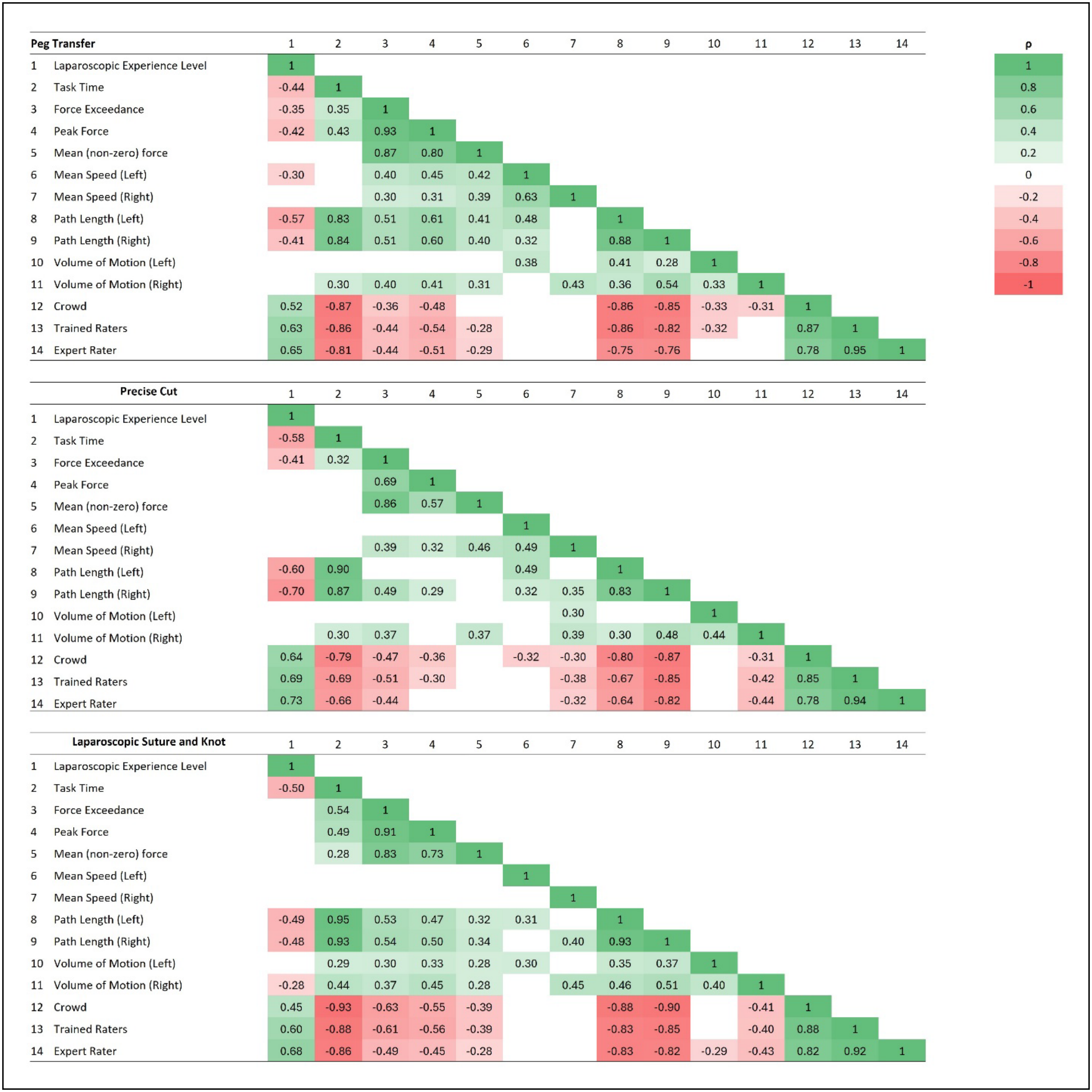
Correlation matrix of all objective and subjective evaluation methods for each task. Only significant values are shown, therefore colored fields represent p < 0.05, white fields represent p ≥ 0.05. The strength of the correlation is indicated by the intensity of the green (positive correlation) and red (negative correlation) colors.

In terms of motion metrics, the path length of both hands correlated moderately to strongly with laparoscopic experience in all tasks (left: ρ = -0.49 to -0.60; p < 0.001; right: ρ = -0.41 to -0.7; all p < 0.003). Also, a very strong correlation between path length and task time could be seen in all tasks. Other motion metrics (e.g. speed, volume of motion) appeared to correlate only selectively and weakly with laparoscopic experience.

The subjective assessments showed the strongest correlations with laparoscopic experience. However among these, the crowd derived GOALS assessment had the weakest correlation (ρ = 0.45 to 0.64; all p ≤ 0.001), whereas trained raters’ GOALS showed a stronger correlation (ρ = 0.6 to 0.69; all p < 0.001) and the expert rater GOALS achieved the best correlation with laparoscopic experience (ρ = 0.65 to 0.73; all p < 0.001). Furthermore, between GOALS assessments and task time as well as path length a strong negative correlation could be seen throughout all tasks.

### Comparing the predictive power

In the univariate ordinal regression analysis for the Peg Transfer, task time, peak force, path length of both hands, and all GOALS assessments were significant predictive factors for surgical experience (Figure 3 & Supplementary Material Table 3).

**Figure 3:**
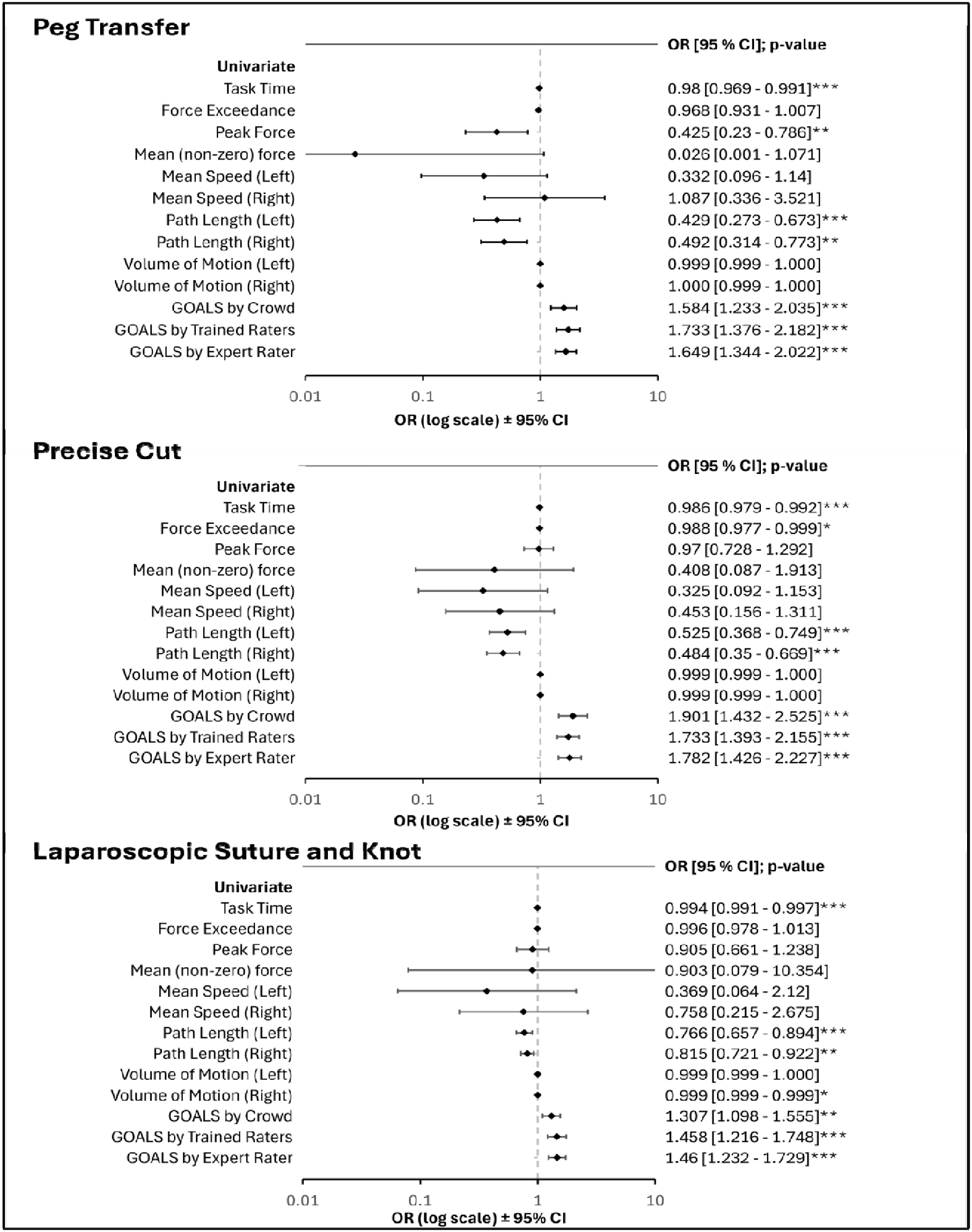
Forest plots for the univariate ordinal regression analysis of all objective and subjective variables with laparoscopic experience as dependent variable. * p < 0.05; ** p < 0.01; *** p < 0.001.

For the Precise Cut task, the univariate analysis identified task time, force exceedance, path length of both hands, and all GOALS assessment methods as significant predictive factors (Figure 3).

In univariate analysis of the laparoscopic Suture and Knot task, task time, volume of motion of the right hand, path length of both hands, and all GOALS assessments showed significance as predictive factors (Figure 3).

Across all tasks, the VIF indicated, in particular, relevant multicollinearity among the selected predictors, especially in the GOALS assessments by trained raters and experts. Therefore, results of the multivariable regression were not considered sufficiently stable for reliable interpretation and are only presented for transparency (Supplementary Material Table 3).

### Distinguishing surgical training

To evaluate how well objective and subjective parameters identified trained participants, AUCs were calculated (Table 2) using a dichotomized grouping of participants (untrained vs. all others)

Among objective metrics, only task time (AUCs: 0.848 – 0.903) and path length (AUCs: 0.765 – 0.901) showed acceptable or even outstanding AUCs across all tasks. GOALS assessment showed in general a good differentiation with AUCs depending on the raters experience. Crowd raters consistently showed acceptable AUCs (AUCs: 0.775 – 0.884), whereas trained raters (AUCs: 0.867 - 0.938) and expert raters (AUCs: 0.903 – 0.936) had excellent and outstanding AUCs.

When comparing the cut-off values derived from Youden’s index, crowd raters had significantly higher cut-off values across all tasks, whereas trained and expert raters produced the lower and similar cut-off values (Table 2). For these cut-off values, sensitivity improved in the Peg Transfer (crowd: 78.9%; trained raters: 81.6%; experts: 89.5%) and in the laparoscopic Suture and Knot task (crowd: 73.7%; trained raters: 84.2%; experts: 89.5%), with increasing expertise of the raters. Specificity in the Laparoscopic Suture and Knot task was identical for all raters (76.9%), whereas in the Peg Transfer task, the trained raters achieved the best specificity (crowd: 92.3%; trained raters: 100%; experts: 84.6%). In the Precise Cut task, all subjective assessments showed identical sensitivity (81.6%) and specificity (92.3%).

### Inter-rater reliability of the rating methods

Across all tasks, the inter-rater reliability was analyzed separately for each assessment method and also between assessment methods (Supplementary Material Table 4). Here, all rating modalities showed excellent inter-rater reliability (crowd: α = 0.99; trained: α = 0.963; experts: α = 0.985).

The overall inter-rater reliability of all groups (α = 0.845) was also quite strong. Inter-group comparison revealed an adequate ICC between expert and crowd raters (α = 0.674) and trained and crowd raters (α = 0.716). The ICC of experts and trained raters (α = 0.966) showed the strongest inter-rater reliability.

## DISCUSSION

There is a great need for surgical skill assessment in research and surgical training, but its implementation is often compromised by a lack of sufficient knowledge about the advantages, disadvantages, and the reliability of individual assessment methods. As a consequence, the methods used to assess surgical skills are diverse and vary greatly due to a lack of standardization and a lack of data for comparing the different methods.

This study is the first to comprehensively evaluate and compare different methods of assessing skills - including subjective ratings by surgical experts, trained raters and an online crowd as well as objective performance metrics - to predict laparoscopic experience levels and training status. Our findings offer insight into the reliability and feasibility of various approaches in terms of predicting the laparoscopic experience level, which was defined based on the training status and the total number of laparoscopic cases, which correlates better with surgical performance than weekly exposure or years of experience and surgical performance.(15)

### Differentiating laparoscopic experience levels

Objective metrics demonstrated only partial effectiveness in differentiating laparoscopic experience levels. While path length and task time showed the most promising discriminatory ability, force-related parameters played a smaller role than anticipated. This finding aligns with the results of Kowalewski and Horeman, with the latter reporting that mean non-zero force did not change with increasing experience, while peak force was able to distinguish between experience levels.(16,17) The latter was also evident in our results as a similar tendency, albeit not significant.(17)

In contrast, the subjective GOALS assessments by experts, trained raters and crowd raters showed robust differentiation between the experience groups. These findings are consistent with previous studies in which GOALS proved effective in distinguishing laparoscopic experience levels. However, it should be noted that most of these studies mainly included surgical residents.(4,18) As a result, these studies were limited in their ability to evaluate the discriminatory ability of GOALS across more advanced levels of laparoscopic expertise – an aspect that the present study was able to address by including surgeons with a broader range of laparoscopic experience. Here, compared to all other metrics, differentiation was most pronounced for expert and trained raters, who also showed a tendency toward better separation between higher experience levels.

Highlighting the central role of subjective assessment, task time, path length, and all GOALS assessments showed comparably strong univariate correlations with laparoscopic experience, with expert GOALS ratings consistently showing the strongest association across all tasks. The strong correlation observed between GOALS ratings and the objective metrics is unsurprising: GOALS — particularly its efficiency domain — plausibly captures the same economy of motion that task time and path length measure directly. Because of this pronounced overlap, we did not rely on the planned multivariate model; the univariate correlations reported above therefore form the basis for the conclusions drawn in this section.

### Identifying trained vs. untrained participants

To put our findings into a practical perspective, an AUC analysis was used to investigate the most important parameters for identifying trained participants based on their laparoscopic performance. Here, too, the task time, path length and GOALS assessments were the only significant parameters across all tasks with an acceptable AUC value. Again, experts and trained raters consistently showed the best sensitivities and specificities. These results imply that trained raters can balance accurate detection of trained performance with a reduced risk of overestimation, aligning closely with expert judgment. Task time also showed strong predictive power, followed by path length, whose predictive power was, however, partially influenced by task and hand. Other objective metrics, like force, failed to reliably separate groups and therefore may be insufficient as standalone screening tools for basic competency decisions.

### Interactions between assessment metrics

Rating is by definition subjective and the high correlations between path length, task time and all GOALS assessments suggest that the mentioned objective parameters might influence the raters. Interestingly, the correlation seems to weaken as rater professionalism increases, indicating that crowd raters may rely more on task time and path length, while expert raters are less influenced by these factors.

In line with this and like Holst and Paley, we also found that crowd raters consistently gave slightly higher GOALS scores compared to expert and trained raters and that this overestimation was particularly pronounced in the laparoscopically less experienced groups.(19,20) This systematic overestimation should be taken into account when comparing GOALS scores from crowd raters with those from trained or expert raters, and especially when defining cut-off values.

### Considerations for practical use in training and research

Based on our findings, GOALS assessments – particularly those by experts – demonstrated the best discriminatory performance for laparoscopic skill evaluation within this simulated, box-trainer setting, although this may not directly translate to intraoperative or other clinical assessment context. However, expert evaluations are inherently limited by availability, time constraints, and potential subjectivity, which restrict their practicality for large-scale training programs or research projects. Trained raters may represent a practical alternative, offering a favorable balance of rating precision, reliability and resource efficiency. Although the limited evidence on trained raters makes it difficult to contextualize, our results and previous research suggest that trained raters can achieve a level of consistency in their ratings comparable to expert raters.(12) These findings have direct practical relevance for the design of training curricula and quality-control programmes, where trained raters would reduce reliance on scarce expert time without a major loss of assessment accuracy. The Crowd assessments showed sufficient agreement with the expert ratings, similarly as described by Olsen et al., but have the disadvantage of high costs and slightly impaired discriminatory power.(11) In studies with high data volumes, a viable approach would be to have the majority of evaluations carried out by trained or crowd raters and only have individual videos evaluated by expert raters for quality control purposes and to obtain information on interrater reliability.

In training scenarios, objective metrics such as task time and path length may serve as efficient first-line screening tools for basic competency, while subjective GOALS assessments remain essential for more nuanced evaluation. In a clinical setting, it can be difficult to measure path length and other motion parameters reliably, so there is also a limitation here, but the rise of robotic surgery could have a positive impact on the automated and standardized measurement and investigation of objective parameters.(21)

Future research should therefore focus less on identifying single “best” metrics and more on integrating objective and subjective measures into hybrid assessment models tailored to specific educational decisions.

## Limitations

The experimental setting allowed the objective comparison of novices and laparoscopic experts but the simple tasks may not reflect the complex skills needed in real scenarios, potentially underestimating the impact of greater laparoscopic experience and therefore offering only limited transferability to clinical reality.

Moreover, because the experience groups were defined by laparoscopic case volume, they also differed systematically in age, occupation and general training exposure — the untrained and novice groups consisted predominantly of medical students and junior trainees, whereas the intermediate and experienced groups consisted mainly of practicing surgeons — and these factors cannot be fully separated from the experience-based group definition itself. While Ackermann et al. found that case volume remained the strongest correlate of performance even compared to age and other factors, our design cannot exclude some residual contribution of general professional maturation or non-laparoscopic surgical training to the observed group differences.(15)

The relatively small sample size may affect the generalizability of our findings and the statistical power, particularly for the evaluation of discrimination strength in the AUC and regression models. A larger cohort might provide finer differentiation between experience levels and more robust validation of the predictive metrics. The limited sample size, which leads to even smaller groups of experienced individuals, could also explain the generally poorer performance of all metrics in distinguishing between more experienced groups, as the apparent consolidation of skills in these groups goes along with only little improvements, making the respective differences in measurable skill smaller and thus more difficult to detect. This is particularly relevant for the intermediate and experienced subgroups, whose limited size may widen confidence intervals, reduce the stability of the regression models, and limit the generalizability of the cut-off values. Nevertheless, the consistency of our results across all tasks indicate a systematic effect and support the reliability of the observed patterns despite the limited sample size.

## Conclusion

The assessment of laparoscopic skill and experience is essential to provide competency-based education, monitoring of surgical learning curves and for investigating surgical performance. Among the various assessment modalities for laparoscopic skills in a simulated setting, GOALS ratings outperform objective metrics in terms of discrimination of laparoscopic experience and training. Expert rating demonstrated the best discriminatory performance here, but trained raters represent a valid, more efficient, and scalable alternative with only little compromise on assessment quality. In general, the transferability of our findings to a clinical setting might be limited and warrants further research.

## Data Availability

Data will be published separately within a Dataset publication

## Supplementary Material

Supplementary Figure 1: Trial scheme

Supplementary Table 1: Definitions and units for the objective metrics measured

Supplementary Table 2: Detailed comparison of all variables untrained, novice, intermediate and experienced participants in all tasks.

Supplementary Table 3: Uni- and multivariate ordinal regression analysis including tests for multicollinearity (VIF = variance inflation factor)

Supplementary Table 4: Inter rater reliability using the Intraclass Correlation coefficient (ICC)

