## Supplementary Material for "Scaling skill: comparing subjective versus objective assessments of simulated laparoscopic performance to differentiate laparoscopic experience"

Supplementary Figure 1: Trial scheme including and analysing 51 participants (no exclusions)

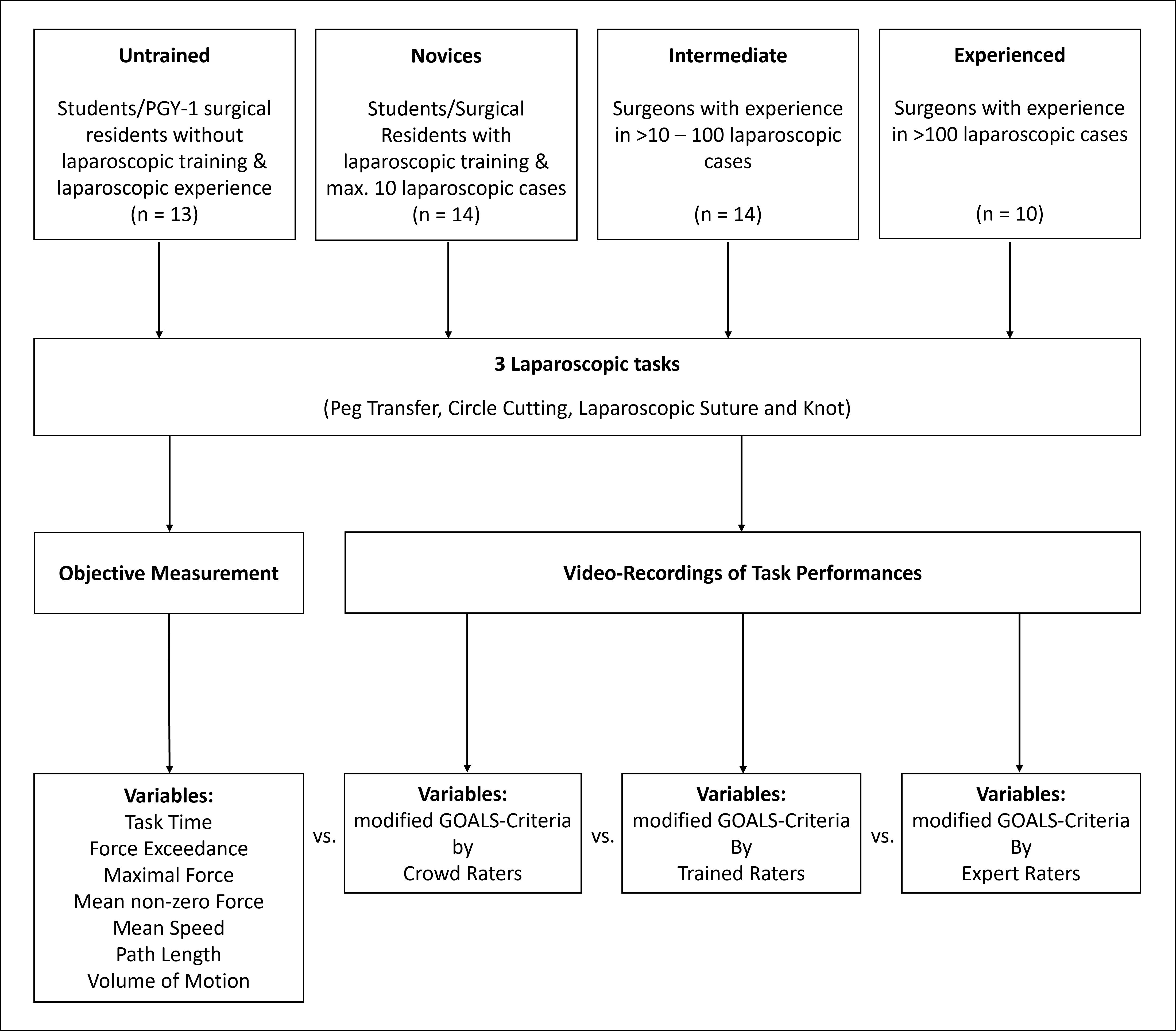

Supplementary Table 1: Definitions and units for the objective metrics measured

| **Variable** | **Unit** | **Definition** |
| --- | --- | --- |
| Task time | [s] | Time needed to complete the task |
| Peak Force | [N] | Peak Force exerted during any task |
| Mean (non-zero) Force | [N] | Mean force during tissue interaction excluding periods with zero force input |
| Force Exceedance | [n] | Frequency of exceedance above a defined force level of 2 N |
| Instrument Speed (left/right) | [cm/s] | The speed of the respective instrument |
| Instrument Path Length (left/right) | [m] | The path length that the respective instrument has been moved over the whole task |
| Volume of Motion (left/right) | [cm^3^] | The volume of motion of the respective instrument over the whole task |

Supplementary Table 2: Detailed comparison of all variables untrained, novice, intermediate and experienced participants in all tasks. Significant p-values are marked bold.

|  |  | **Untrained**  **Group 1** | | **Novices**  **Group 2** | **Intermediates**  **Group 3** | **Experienced**  **Group 4** | **P-Values** | | | | | | |
| --- | --- | --- | --- | --- | --- | --- | --- | --- | --- | --- | --- | --- | --- |
|  |  | Median (IQR) | | Median (IQR) | Median (IQR) | Median (IQR) | Overall | Untrained  vs.  Novices | Untrained  vs. Intermediates | Untrained  vs.  Experienced | Novices  vs. Intermediates | Novices  vs. Experienced | Intermediates vs. Experienced |
| **Peg transfer** | |  | |  |  |  |  |  |  |  |  |  |  |
|  | Task Time [s] | | 239.8 (198.4-258.1) | 153.6 (134.1-179.4) | 153.2 (120.1-190.8) | 161.1 (125.8-208.7) | **< 0.001** | **0.001** | **< 0.001** | **0.019** | 1 | 1 | 1 |
|  | Force Exceedance [n] | | 6 (2.5-20) | 5 (1.8-15.3) | 2.5 (0.8-5) | 1.5 (0-6.5) | 0.096 | 1 | 0.356 | 0.254 | 0.857 | 0.597 | 1 |
|  | Peak Force [N] | | 3.6 (2.5-3.7) | 2.9 (2.4-3.6) | 2.4 (2.1-3.1) | 2.3 (1.7-3) | **0.029** | 1 | 0.147 | 0.066 | 0.734 | 0.343 | 1 |
|  | Mean (non-zero) Force [N] | | 0.7 (0.6-0.8) | 0.8 (0.7-0.9) | 0.7 (0.6-0.7) | 0.6 (0.6-0.8) | 0.061 | 1 | 1 | 1 | 0.106 | 0.196 | 1 |
|  | Mean Speed (Left) [cm/s] | | 2.7 (2.6-3.1) | 3.2 (2.8-3.4) | 2.5 (2.4-3) | 2.6 (2.4-2.8) | **0.01** | 0.517 | 1 | 0.969 | **0.041** | **0.015** | 1 |
|  | Mean Speed (Right) [cm/s] | | 2.6 (2.4-2.8) | 3 (2.6-3.5) | 2.7 (2.5-3.1) | 2.6 (2.5-2.9) | **0.029** | **0.038** | 0.38 | 1 | 1 | 0.246 | 1 |
|  | Path Length (Left) [m] | | 5.3 (4.9-6.9) | 4.4 (3.9-5.1) | 3.4 (3.1-4.1) | 3.6 (2.9-4.6) | **< 0.001** | 0.365 | **< 0.001** | **0.007** | 0.157 | 0.72 | 1 |
|  | Path Length (Right) [m] | | 5.2 (4.2-6) | 4.1 (3.6-5.4) | 3.6 (3-4.5) | 3.5 (2.9-4.9) | **0.021** | 0.597 | **0.032** | 0.067 | 1 | 1 | 1 |
|  | Volume of Motion (Left) [cm^3^] | | 5299.6 (4593.5-7256.5) | 5590 (4708.1-7529.6) | 5289.3 (4178.7-6825.7) | 5936.3 (4789.6-7272.4) | 0.79 | 1 | 1 | 1 | 1 | 1 | 1 |
|  | Volume of Motion (Right) [cm^3^] | | 7000.5 (5325.1-9470.6) | 8932.9 (6646.4-9979) | 7944.1 (6831.5-11961.1) | 7604.2 (6087.4-9434.8) | 0.56 | 1 | 1 | 1 | 1 | 1 | 1 |
|  | GOALS by Crowd Raters | | 13.3 (11.4-14.2) | 15.1 (14.4-16.8) | 16.7 (14.1-17.7) | 16.4 (15.4-17.3) | **< 0.001** | 0.055 | **0.001** | **0.006** | 1 | 1 | 1 |
|  | GOALS by Trained Raters | | 7 (6-8) | 11.3 (10-13) | 12.3 (10.5-13.6) | 12.3 (11.5-15) | **< 0.001** | **0.009** | **< 0.001** | **< 0.001** | 1 | 1 | 1 |
|  | GOALS by Expert Rater | | 6 (4.5-7.5) | 11.5 (9.9-13) | 12.5 (9.9-14) | 13 (12.4-15.6) | **< 0.001** | **0.008** | **< 0.001** | **< 0.001** | 1 | 0.848 | 1 |
| **Precise cut** | | | **Untrained**  **Group 1** | **Novices**  **Group 2** | **Intermediates**  **Group 3** | **Experienced**  **Group 4** |  | **P-Values** |  |  |  |  |  |
|  | | | Median (IQR) | Median (IQR) | Median (IQR) | Median (IQR) | Overall | Untrained  vs.  Novices | Untrained  vs. Intermediates | Untrained  vs.  Experienced | Novices  vs. Intermediates | Novices  vs. Experienced | Intermediates vs. Experienced |
|  | Task Time [s] | | 341.8 (276.3-409) | 232.4 (168.8-304.9) | 215.8 (137.5-232.6) | 162.5 (104-256.8) | **< 0.001** | 0.067 | **< 0.001** | **0.001** | 1 | 1 | 1 |
|  | Force Exceedance [n] | | 41 (22.5-71.5) | 29 (12-68) | 13 (3.8-42.5) | 20 (0.8-32.3) | **0.033** | 1 | 0.115 | 0.075 | 0.851 | 0.536 | 1 |
|  | Peak Force [N] | | 3.6 (3.1-4.5) | 3.5 (2.8-5.2) | 3.8 (2.8-5.8) | 2.8 (2.1-4.6) | 0.484 | 1 | 1 | 1 | 1 | 1 | 0.762 |
|  | Mean (non-zero) Force [N] | | 0.9 (0.8-1) | 0.9 (0.7-1.3) | 0.7 (0.6-1) | 0.8 (0.7-1) | 0.176 | 1 | 0.452 | 1 | 0.482 | 1 | 1 |
|  | Mean Speed (Left) [cm/s] | | 2 (1.8-2.3) | 2.3 (2-2.5) | 1.8 (1.6-2.2) | 1.9 (1.7-2.1) | 0.089 | 1 | 1 | 1 | 0.199 | 0.176 | 1 |
|  | Mean Speed (Right) [cm/s] | | 2.5 (2.3-2.8) | 2.6 (2.1-3.1) | 2.1 (2-2.7) | 2.5 (2-2.7) | 0.262 | 1 | 0.469 | 1 | 0.638 | 1 | 1 |
|  | Path Length (Left) [m] | | 4.6 (3.7-7.6) | 3.7 (2.8-5) | 2.7 (2.2-3.2) | 2.5 (1.5-3.2) | **< 0.001** | 0.618 | **0.002** | **0.001** | 0.284 | 0.159 | 1 |
|  | Path Length (Right) [m] | | 8.3 (6.5-9.5) | 5 (4.6-6.8) | 3.9 (3.4-4.5) | 3.5 (2.6-4.4) | **< 0.001** | 0.222 | **< 0.001** | **< 0.001** | 0.162 | 0.094 | 1 |
|  | Volume of Motion (Left) [cm^3^] | | 7604.6 (5012-9280.2) | 7726.1 (5180-10866.8) | 5150.7 (3863.5-7177.1) | 7794.6 (5307.6-9117.6) | 0.155 | 1 | 0.553 | 1 | 0.223 | 1 | 0.617 |
|  | Volume of Motion (Right) [cm^3^] | | 8395.1 (6435.8-11100.2) | 11712.8 (7417.2-14535) | 7502.4 (5110.5-9623.7) | 7056 (6186.3-7763.1) | 0.092 | 1 | 1 | 1 | 0.19 | 0.186 | 1 |
|  | GOALS by Crowd Raters | | 11.8 (10.1-12.9) | 14.3 (11.9-15.5) | 15.7 (14.1-16.3) | 15.9 (14.8-17.3) | **< 0.001** | 0.134 | **< 0.001** | **< 0.001** | 0.753 | 0.244 | 1 |
|  | GOALS by Trained Raters | | 6.5 (5-7.3) | 9.8 (7.3-12.4) | 11.5 (10.4-13.5) | 14 (10.5-14.8) | **< 0.001** | 0.088 | **< 0.001** | **< 0.001** | 0.967 | 0.113 | 1 |
|  | GOALS by Expert Rater | | 6 (4.3-7.5) | 11 (8.1-12) | 12 (10.1-13.3) | 14 (12-16) | **< 0.001** | 0.068 | **< 0.001** | **< 0.001** | 1 | 0.052 | 0.922 |
| **Laparoscopic suture and knot** | | | **Untrained**  **Group 1** | **Novices**  **Group 2** | **Intermediates**  **Group 3** | **Experienced**  **Group 4** |  | **P-Values** |  |  |  |  |  |
|  | | | Median (IQR) | Median (IQR) | Median (IQR) | Median (IQR) | Overall | Untrained  vs.  Novices | Untrained  vs. Intermediates | Untrained  vs.  Experienced | Novices  vs. Intermediates | Novices  vs. Experienced | Intermediates vs. Experienced |
|  | Task Time [s] | | 588.5 (442.6-600.1) | 283.9 (219.6-513.4) | 252.8 (196.4-524.9) | 243.7 (181.8-365) | **0.002** | **0.037** | **0.021** | **0.002** | 1 | 1 | 1 |
|  | Force Exceedance [n] | | 12 (3.5-32) | 18.5 (0.8-73.5) | 10 (0.8-38) | 4 (1-26.8) | 0.783 | 1 | 1 | 1 | 1 | 1 | 1 |
|  | Peak Force [N] | | 3.2 (2.7-4.5) | 3.3 (2-5.3) | 3.4 (2-4.5) | 2.7 (2.4-3.6) | 0.66 | 1 | 1 | 1 | 1 | 1 | 1 |
|  | Mean (non-zero) Force [N] | | 0.8 (0.7-0.8) | 0.9 (0.7-1.1) | 0.8 (0.7-0.9) | 0.7 (0.6-0.8) | 0.239 | 1 | 1 | 1 | 1 | 0.384 | 0.686 |
|  | Mean Speed (Left) [cm/s] | | 2.3 (2.2-2.5) | 2.4 (2.2-2.8) | 2.3 (2.2-2.5) | 2.2 (2-2.3) | 0.21 | 1 | 1 | 1 | 1 | 0.204 | 1 |
|  | Mean Speed (Right) [cm/s] | | 2.7 (2.4-3) | 2.8 (2.4-3) | 2.6 (2.4-2.7) | 2.7 (2.6-2.9) | 0.407 | 1 | 1 | 1 | 0.716 | 1 | 1 |
|  | Path Length (Left) [m] | | 10.6 (9.2-12.4) | 6.7 (3.6-11.3) | 5.4 (3.5-10.6) | 4.4 (3.6-7.6) | **0.005** | 0.233 | **0.046** | **0.004** | 1 | 0.74 | 1 |
|  | Path Length (Right) [m] | | 13.8 (9.2-15.4) | 8.4 (4.7-13.2) | 5.6 (4.4-11.8) | 5.7 (4.7-9) | **0.006** | 0.205 | **0.02** | **0.011** | 1 | 1 | 1 |
|  | Volume of Motion (Left) [cm^3^] | | 11791.2 (9930.8-13836.1) | 9434.2 (6352-13467.2) | 10462.3 (8208.4-12828.5) | 9847.5 (7179.7-11690.8) | 0.38 | 0.828 | 1 | 0.767 | 1 | 1 | 1 |
|  | Volume of Motion (Right) [cm^3^] | | 11003.7 (9366.7-15739.5) | 9471.3 (7893.3-14853.4) | 8007 (6462.3-10013.2) | 9307.1 (8396.1-11097.7) | **0.048** | 1 | **0.03** | 1 | 0.842 | 1 | 1 |
|  | GOALS by Crowd Raters | | 9.6 (8.4-11.3) | 11.3 (9.5-14.9) | 14.3 (10-15.3) | 12.7 (11.7-16.5) | **0.014** | 0.435 | 0.074 | **0.015** | 1 | 0.966 | 1 |
|  | GOALS by Trained Raters | | 6 (4.8-6.8) | 8 (6.3-12.3) | 10 (7-13.1) | 12 (8.9-14.6) | **< 0.001** | 0.097 | **0.004** | **< 0.001** | 1 | 0.408 | 1 |
|  | GOALS by Expert Rater | | 5 (4-6.3) | 7.3 (5.9-13) | 9.5 (7.1-13.5) | 13.5 (9.4-14.1) | **< 0.001** | 0.054 | **0.003** | **< 0.001** | 1 | 0.13 | 0.888 |

Supplementary Table 3: Univariate ordinal regression analysis with collinearity diagnostics (tolerance and variance inflation factor, VIF) for the candidate predictors of the planned multivariable model. Odds ratios above 1 indicate a higher likelihood of a higher experience category. The outcome coding of the ordinal regression was 0 = untrained to 3 = experienced. Multivariable estimates are not reported because several predictors showed VIF > 10. Significant p-values are marked bold.

Abbreviations: PLUM = Test of parallel lines; n.e. = not estimable, the log-likelihood of the unconstrained model exceeded that of the constrained model, confirming non-convergence

|  |  | **Odds Ratio** | **[95 % CI]** | **P-Value** | **P-value PLUM** | **Tolerance** | **VIF** |
| --- | --- | --- | --- | --- | --- | --- | --- |
| **Peg transfer** | **Univariate** |  |  |  |  |  |  |
|  | Task Time | 0.98 | 0.969 - 0.991 | **0.001** | n.e. |  |  |
|  | Force Exceedance | 0.968 | 0.931 - 1.007 | 0.102 | n.e. |  |  |
|  | Peak Force | 0.425 | 0.23 - 0.786 | **0.006** | 0.845 |  |  |
|  | Mean (non-zero) force | 0.026 | 0.001 - 1.071 | 0.054 | n.e. |  |  |
|  | Mean Speed (Left) | 0.332 | 0.096 - 1.14 | 0.08 | n.e. |  |  |
|  | Mean Speed (Right) | 1.087 | 0.336 - 3.521 | 0.889 | n.e. |  |  |
|  | Path Length (Left) | 0.429 | 0.273 - 0.673 | **<0.001** | n.e. |  |  |
|  | Path Length (Right) | 0.492 | 0.314 - 0.773 | **0.002** | 0.518 |  |  |
|  | Volume of Motion (Left) | 0.999 | 0.999 - 1.000 | 0.787 | 0.917 |  |  |
|  | Volume of Motion (Right) | 1 | 0.999 - 1.000 | 0.579 | 0.344 |  |  |
|  | GOALS by Crowd | 1.584 | 1.233 - 2.035 | **<0.001** | n.e. |  |  |
|  | GOALS by Trained Raters | 1.733 | 1.376 - 2.182 | **<0.001** | n.e. |  |  |
|  | GOALS by Expert Rater | 1.649 | 1.344 - 2.022 | **<0.001** | 0.161 |  |  |
|  | **Multivariate** |  |  |  |  |  |  |
|  | Task Time |  |  |  |  | 0.136 | 7.342 |
|  | Peak Force |  |  |  |  | 0.517 | 1.935 |
|  | Path Length (Left) |  |  |  |  | 0.125 | 7.972 |
|  | Path Length (Right) |  |  |  |  | 0.147 | 6.825 |
|  | GOALS by Crowd |  |  |  |  | 0.184 | 5.424 |
|  | GOALS by Trained Raters |  |  |  |  | 0.034 | 29.409 |
|  | GOALS by Expert Rater |  |  |  |  | 0.059 | 16.993 |
|  |  | **Odds Ratio** | **[95 % CI]** | **P-Value** | **P-value PLUM** | **Tolerance** | **VIF** |
| **Precise cut** | **Univariate** |  |  |  |  |  |  |
|  | Task Time | 0.986 | 0.979 - 0.992 | **<0.001** | n.e. |  |  |
|  | Force Exceedance | 0.988 | 0.977 - 0.999 | **0.034** | 0.508 |  |  |
|  | Peak Force | 0.97 | 0.728 - 1.292 | 0.834 | 0.764 |  |  |
|  | Mean (non-zero) force | 0.408 | 0.087 - 1.913 | 0.255 | 0.349 |  |  |
|  | Mean Speed (Left) | 0.325 | 0.092 - 1.153 | 0.082 | 0.230 |  |  |
|  | Mean Speed (Right) | 0.453 | 0.156 - 1.311 | 0.144 | 0.319 |  |  |
|  | Path Length (Left) | 0.525 | 0.368 - 0.749 | **<0.001** | n.e. |  |  |
|  | Path Length (Right) | 0.484 | 0.35 - 0.669 | **<0.001** | n.e. |  |  |
|  | Volume of Motion (Left) | 0.999 | 0.999 - 1.000 | 0.463 | n.e. |  |  |
|  | Volume of Motion (Right) | 0.999 | 0.999 - 1.000 | 0.209 | 0.066 |  |  |
|  | GOALS by Crowd | 1.901 | 1.432 - 2.525 | **<0.001** | 0.815 |  |  |
|  | GOALS by Trained Raters | 1.733 | 1.393 - 2.155 | **<0.001** | 0.756 |  |  |
|  | GOALS by Expert Rater | 1.782 | 1.426 - 2.227 | **<0.001** | 0.417 |  |  |
|  | **Multivariate** |  |  |  |  |  |  |
|  | Task Time |  |  |  |  | 0.107 | 9.336 |
|  | Force Exceedance |  |  |  |  | 0.507 | 1.974 |
|  | Path Length (Left) |  |  |  |  | 0.152 | 6.565 |
|  | Path Length (Right) |  |  |  |  | 0.076 | 13.210 |
|  | GOALS by Crowd |  |  |  |  | 0.119 | 8.414 |
|  | GOALS by Trained Raters |  |  |  |  | 0.063 | 15.791 |
|  | GOALS by Expert Rater |  |  |  |  | 0.096 | 10.458 |
|  |  | **Odds Ratio** | **[95 % CI]** | **P-Value** | **P-value PLUM** | **Tolerance** | **VIF** |
| **Laparoscopic suture and knot** | **Univariate** |  |  |  |  |  |  |
|  | Task Time | 0.994 | 0.991 - 0.997 | **0.001** | 0.193 |  |  |
|  | Force Exceedance | 0.996 | 0.978 - 1.013 | 0.619 | 0.250 |  |  |
|  | Peak Force | 0.905 | 0.661 - 1.238 | 0.532 | 0.881 |  |  |
|  | Mean (non-zero) force | 0.903 | 0.079 - 10.354 | 0.934 | 0.095 |  |  |
|  | Mean Speed (Left) | 0.369 | 0.064 - 2.12 | 0.264 | 0.366 |  |  |
|  | Mean Speed (Right) | 0.758 | 0.215 - 2.675 | 0.666 | n.e. |  |  |
|  | Path Length (Left) | 0.766 | 0.657 - 0.894 | **0.001** | 0.690 |  |  |
|  | Path Length (Right) | 0.815 | 0.721 - 0.922 | **0.001** | 0.861 |  |  |
|  | Volume of Motion (Left) | 0.999 | 0.999 - 1.000 | 0.258 | 0.911 |  |  |
|  | Volume of Motion (Right) | 0.999 | 0.999 - 0.999 | **0.043** | 0.427 |  |  |
|  | GOALS by Crowd | 1.307 | 1.098 - 1.555 | **0.003** | 0.604 |  |  |
|  | GOALS by Trained Raters | 1.458 | 1.216 - 1.748 | **<0.001** | 0.329 |  |  |
|  | GOALS by Expert Rater | 1.46 | 1.232 - 1.729 | **<0.001** | 0.173 |  |  |
|  | **Multivariate** |  |  |  |  |  |  |
|  | Task Time |  |  |  |  | 0.052 | 19.109 |
|  | Path Length (Left) |  |  |  |  | 0.086 | 11.606 |
|  | Path Length (Right) |  |  |  |  | 0.092 | 10.857 |
|  | Volume of Motion (Right) |  |  |  |  | 0.568 | 1.761 |
|  | GOALS by Crowd |  |  |  |  | 0.125 | 7.971 |
|  | GOALS by Trained Raters |  |  |  |  | 0.077 | 12.962 |
|  | GOALS by Expert Rater |  |  |  |  | 0.096 | 10.450 |

Supplementary Table 4: Pairwise comparison of selected AUCs that discriminated significantly between untrained and trained participants in all three tasks. Below the diagonal: p-value of DeLong’s test for paired ROC curves; p-values < 0.05 in bold. Above the diagonal: difference in AUC (row minus column). Analyses were exploratory and are reported unadjusted.

| **Task** | **Variable** | **AUC** | **Task time** | **Path length (L)** | **Path length (R)** | **GOALS crowd** | **GOALS trained** | **GOALS expert** |
| --- | --- | --- | --- | --- | --- | --- | --- | --- |
| **Peg Transfer** | Task time | 0.903 |  | +0.053 | +0.138 | +0.037 | -0.035 | -0.033 |
|  | Path length (L) | 0.850 | 0.191 |  | +0.085 | -0.016 | -0.088 | -0.086 |
|  | Path length (R) | 0.765 | **0.004** | **0.032** |  | -0.101 | -0.173 | -0.171 |
|  | GOALS crowd | 0.866 | 0.276 | 0.689 | **0.027** |  | -0.072 | -0.070 |
|  | GOALS trained | 0.938 | 0.337 | 0.070 | **0.005** | 0.129 |  | +0.002 |
|  | GOALS expert | 0.936 | 0.402 | 0.108 | **0.008** | 0.164 | 0.872 |  |
| **Precise Cut** | Task time | 0.883 |  | +0.049 | -0.018 | -0.001 | -0.022 | -0.036 |
|  | Path length (L) | 0.834 | 0.110 |  | -0.067 | -0.050 | -0.071 | -0.085 |
|  | Path length (R) | 0.901 | 0.477 | 0.104 |  | +0.017 | -0.004 | -0.018 |
|  | GOALS crowd | 0.884 | 0.977 | 0.255 | 0.572 |  | -0.021 | -0.035 |
|  | GOALS trained | 0.905 | 0.573 | 0.162 | 0.890 | 0.459 |  | -0.014 |
|  | GOALS expert | 0.919 | 0.410 | 0.103 | 0.672 | 0.329 | 0.630 |  |
| **Laparoscopic Suture and Knot** | Task time | 0.848 |  | +0.042 | +0.038 | +0.073 | -0.019 | -0.055 |
|  | Path length (L) | 0.806 | 0.230 |  | -0.004 | +0.031 | -0.061 | -0.097 |
|  | Path length (R) | 0.810 | 0.278 | 0.925 |  | +0.035 | -0.057 | -0.093 |
|  | GOALS crowd | 0.775 | **0.032** | 0.550 | 0.394 |  | -0.092 | -0.128 |
|  | GOALS trained | 0.867 | 0.626 | 0.226 | 0.207 | **0.039** |  | -0.036 |
|  | GOALS expert | 0.903 | 0.189 | **0.050** | 0.063 | **0.014** | 0.252 |  |

Supplementary Table 5: Inter rater reliability using the average-measure Intraclass Correlation coefficient (ICC). Significant p-values are marked bold.

| **Variables** | **ICC** | **95% CI** | **P-Value** |
| --- | --- | --- | --- |
| Expert Rater | 0.985 | 0.980 to 0.989 | **<0.001** |
| Trained Raters | 0.963 | 0.951 to 0.972 | **<0.001** |
| Crowd Raters | 0.99 | 0.988 to 0.992 | **<0.001** |
| All | 0.845 | 0.389 to 0.937 | **<0.001** |
| Expert and Trained Raters | 0.966 | 0.955 to 0.974 | **<0.001** |
| Expert and Crowd Raters | 0.674 | -0.182 to 0.878 | **<0.001** |
| Trained and Crowd Raters | 0.716 | -0.194 to 0.909 | **<0.001** |
